# Association of the SPISE insulin-resistance index with asthma and development of a machine learning prediction model with temporal external validation in US adults: a cross-sectional analysis and prediction model study, NHANES 2009–2018

**DOI:** 10.64898/2026.12.07.26369831

**Authors:** Xuanang Cao, Haokuan Yu, Ran Ma, Yingqian Zhang

## Abstract

**Background:** Asthma and metabolic disease overlap, but insulin resistance has been examined in asthma only through single indices. These indices have not been compared head to head, and none has been carried into an externally validated prediction model. The Single Point Insulin Sensitivity Estimator (SPISE), an insulin-resistance index validated against the euglycaemic clamp, has not been studied in relation to asthma.

**Methods:** We analysed 4588 adults from NHANES 2009–2018. Survey-weighted logistic regression estimated the association between SPISE and self-reported physician-diagnosed asthma; restricted cubic splines characterised the dose–response, and segmented regression located the threshold. Four insulin-related indices were compared head to head under an identical adjustment set, with bootstrap comparison of AUCs. Features agreed on by Boruta, LASSO, and recursive feature elimination fed a gradient boosting model. The model was developed on 2009–2016 data and validated temporally on 2017–2018 data. Logistic recalibration was performed by cross-fitting, and predictions were interpreted with SHAP. Reporting followed the TRIPOD+AI statement.

**Results:** Higher SPISE was independently associated with lower odds of asthma (OR per unit 0.89, 95% CI 0.81–0.98). The association was nonlinear and L-shaped, with a breakpoint at SPISE = 4.55 (95% CI 3.58–5.51). SPISE achieved the best discrimination among the four indices (AUC 0.711), outperforming HOMA-IR and HOMA-BETA after correction for multiple testing. The six-feature gradient boosting model reached an optimism-corrected AUC of 0.691 and retained discrimination in temporal external validation (AUC 0.655, 95% CI 0.615–0.695). Its calibration slope drifted to 2.472; cross-fitted recalibration restored the slope to 0.953 without material loss of discrimination. SHAP attributed 43.8% of the prediction to SPISE, with an L-shaped dependence mirroring the spline analysis.

**Conclusions:** To our knowledge, this is the first analysis of SPISE in relation to asthma. It is also the first asthma prediction model based on an insulin-resistance index to undergo temporal external validation and recalibration. Given a self-reported outcome and modest discrimination, the model is a candidate for research-level risk enrichment rather than clinical screening, and warrants prospective validation.

## Background

Asthma affects hundreds of millions of people and kills about 1000 of them every day, most of which are avoidable [1]. The Global Burden of Disease study put the 2019 total at 262 million cases, 461,000 deaths and 21.6 million disability-adjusted life-years [2]. What has become harder to ignore is how much of that burden overlaps with metabolic disease. Overweight and obesity raise the risk of incident asthma by about half (OR 1.51, 95% CI 1.27–1.80), according to pooled prospective data [3], and the gradient extends below the obesity threshold. Across 16 cohorts and more than 1.16 million participants, every 5 kg/m² of body mass index carried a 32% higher risk of adult asthma (RR 1.32, 95% CI 1.21–1.44) [4]. Waist circumference and weight gain added independent gradients of their own. Asthma and metabolic disturbance therefore look less like conditions that happen to co-occur than like conditions that share a cause, which makes the metabolic indices between them worth examining.

The inflammation that accompanies obesity is low-grade, systemic, and driven by adipose tissue itself. Macrophages infiltrate the tissue, leptin rises while adiponectin falls, and T cells shift towards Th1 and Th17 [5]. The resulting mediators reach the airway through the circulation, where they promote neutrophilic inflammation and hyperresponsiveness [5].

In severe asthma cohorts the clinical signal is already visible. Those with insulin resistance by HOMA-IR have lower lung function, respond less well to bronchodilators and corticosteroids, and lose FEV1 faster each year [6]. Components of the metabolic syndrome have also been linked to lung function in their own right [7].

All of this evidence runs into the same measurement limit. HOMA-IR needs a fasting insulin assay that routine panels do not include; it usually enters models as a category rather than a continuum; and the cohorts behind it are specialty clinics. What population work needs, then, is an index that routine laboratory values define, that varies continuously, and that an independent standard has validated.

Population evidence linking insulin resistance to respiratory disease is recent, and it is scattered. Four studies have used NHANES, each with a different endpoint: asthma exacerbations [8], asthma in US adolescents [9], mortality among people with asthma [10], and asthma–COPD overlap [11]. Each takes a single index, or a family of related ones, as the exposure. None includes SPISE, and only one attempts a comparison. Qu et al. set four TyG–adiposity composites against HOMA-IR and found the composites stronger, but the comparison sits in a supplementary analysis [11]. Nothing in this literature puts several indices on the same footing, with the same endpoint and the same adjustment set, and asks which associates most strongly and which discriminates best.

The SPISE (Single Point Insulin Sensitivity Estimator) index meets all three requirements: it is built from body mass index, fasting triglycerides and HDL cholesterol, with weights fitted against euglycaemic clamp measurements. Against the clamp, its discrimination matches that of the Matsuda index, which requires an oral glucose tolerance test. It needs one fasting lipid panel and a height and weight, which is why it has been proposed for large population studies [12]. In respiratory medicine, SPISE has appeared once, as a measure of insulin resistance in children with obstructive sleep apnoea (Prader–Willi syndrome) [13]. Its relation to asthma in adults has not been examined.

None of this work moves beyond the association: no metabolic index has been turned into a multivariable prediction model, and none has been carried into a later period. Machine learning is now routine in medical prediction [14], but most applications stop at internal validation on a random split. Asthma prediction from the same database follows that pattern: features are chosen and performance judged on random partitions within the same cross-sectional data [15]. Two questions go unasked, and both decide whether a model can travel. The first is whether it still holds in a later period: population characteristics and case mix shift, and calibration degrades with them [16]. The second is upkeep: poor calibration has been called the Achilles heel of predictive analytics, and it needs an updating rule rather than a one-time deployment [17].

Both questions can be answered from a single dataset. In a nationally representative sample of US adults, we characterised the dose–response relation between SPISE and asthma and located its threshold with restricted cubic splines and piecewise regression. Under the same adjustment set, we then compared discrimination across four indices head to head: SPISE, TyG, HOMA-IR and HOMA-BETA. Finally, we built a parsimonious model from routine clinical features selected by consensus across three algorithms, carried it into a later survey cycle for temporal external validation, recalibrated it by cross-fitting, and used SHAP to open up its decision structure.

## Methods

### Study design and data source

This study followed the TRIPOD+AI statement for prediction model research [18]. NHANES is a cross-sectional survey run by the National Center for Health Statistics (NCHS) to describe the health and nutritional status of the US population. It uses a stratified, multistage probability design and collects questionnaire, examination and laboratory data. The NCHS Research Ethics Review Board approved the protocol, and all participants gave written informed consent. We used five cycles, 2009–2018, with 2009–2016 as the development set and 2017–2018 as the temporal external validation set. Clinical trial number: not applicable.

### Definitions of SPISE and asthma

SPISE was calculated as 600 × HDL-C^0.185 / (TG^0.2 × BMI^1.338), with HDL-C and TG in mg/dL and BMI in kg/m² [12]. BMI was derived from measured weight and height (kg/m²). Asthma was defined as a “yes” answer to “Has a doctor or other health professional ever told you that you have asthma?” (item MCQ010) together with a “yes” answer to “Do you still have asthma?” (item MCQ035), which captures current physician-diagnosed asthma.

### Study population and covariates

We included adults aged 20 years or older with non-missing outcome and SPISE data, and excluded anyone missing a covariate (complete-case analysis). The development set contained 2445 participants (205 with asthma) and the validation set 2143 (208 with asthma); the numbers excluded at each step are given in Figure 2. Covariates were demographic (age, sex, race), behavioural (smoking, at least 100 cigarettes in a lifetime [SMQ020]; alcohol, at least 12 drinks in any one year [ALQ110]), comorbid (cardiovascular disease, defined as self-reported stroke [MCQ160F], angina [MCQ160D], congestive heart failure [MCQ160B] or coronary artery disease [MCQ160C]; cancer [MCQ220]) and laboratory based (fasting glucose, glycated haemoglobin, monocyte, lymphocyte, segmented neutrophil and eosinophil counts, red cell distribution width, platelet count).

### Statistical analysis

Analyses used R 4.4.2 and Python 3.13. Baseline characteristics were compared without weighting (Mann–Whitney U test for continuous variables, chi-squared for categorical). Association analyses used survey-weighted logistic regression, with weights set to WTMEC2YR divided by five, the number of combined cycles. Variance estimation accounted for the strata and PSU variables (SDMVSTRA, SDMVPSU). Model 1 was unadjusted. Model 2 adjusted for age, sex and race. Model 3 retained those terms and added fasting glucose, glycated haemoglobin, smoking, alcohol intake, the four leucocyte counts, red cell distribution width, platelet count, and history of cardiovascular disease and cancer. Dose–response shape was examined with restricted cubic splines, with the number of knots chosen by comparing three- to five-knot models and retaining the lowest AIC; three knots gave the best fit [19]. The threshold was then located by segmented regression with a score test for a breakpoint [20, 21]. Sensitivity analyses repeated the fully adjusted model without weights, and entered SPISE in quartiles (first quartile as reference). For the index comparison, each index entered the fully adjusted weighted model separately, and model-based AUCs were compared by bootstrap with 500 replicates (Bonferroni-adjusted α = 0.0167 for three comparisons) [22]. Subgroup analyses used interaction terms on each variable’s original scale, with age and fasting glucose kept continuous; stratum-specific estimates are shown for display only, and interaction p values were judged against 0.0071, the Bonferroni threshold for seven tests.

### Feature selection and model development

Feature selection ran inside the development set only, using Boruta [23], LASSO with lambda.min from 10-fold cross-validation [24], and random-forest recursive feature elimination [25]; the six features selected by all three were carried forward. Models were fitted without survey weights, since the target is individual risk rather than a population-average estimate; the survey design therefore enters the association analyses only. Seven algorithms were compared under repeated 5-fold cross-validation with ten repetitions and identical fold partitions: logistic regression, LASSO, elastic net, random forest, gradient boosting machine [26], k-nearest neighbours and naive Bayes. Hyperparameters were tuned inside the same fold structure, with selection on cross-validated ROC. The GBM grid covered 100, 200 or 300 trees, interaction depth 1, 2 or 3, shrinkage 0.01, 0.05 or 0.1 and a minimum node size of 10 or 20, giving 54 combinations; the other tunable learners were searched over their own grids in the same way. Predictors were centred and scaled before fitting in all seven algorithms. Discrimination was summarised from repeat-averaged out-of-fold predictions, and a prespecified hierarchical rule selected the highest-AUC model, with calibration (Brier score, then slope) breaking ties among AUC-equivalent candidates. For descriptive purposes the F1 score, the harmonic mean of sensitivity and positive predictive value, was also tabulated at a 0.5 probability cut-off; it is threshold-dependent and played no part in the selection rule. SMOTE was applied within each training fold in the comparison stage, with the held-out fold left untreated, so that algorithms sensitive to class imbalance were not disadvantaged at this event rate, and out-of-fold probabilities reflected a balanced rather than the population prior [15]. The final model was refitted on the whole development set without resampling, so that its predicted probabilities retained the population prior, and optimism was estimated and corrected by bootstrap with 500 replicates [22].

### External validation, recalibration and decision curve analysis

The locked model was applied to the 2017–2018 data without retraining. Discrimination was assessed by AUC with DeLong confidence intervals; calibration by slope and Brier score, with the curve inspected graphically; and clinical utility by decision curve analysis [27] at threshold probabilities of 10% and 15%. Logistic recalibration re-estimated the intercept and slope while preserving the rank ordering of risk [28, 29]; the parameters came from 5-fold cross-fitting within the validation set, so that estimation and evaluation did not use the same observations.

### Model interpretation

SHAP values [30] were computed with kernel SHAP on the probability scale in a random subsample of 200 participants from the validation set. Force plots illustrate participants with higher and lower predicted probabilities, and SPISE dependence was summarised by decile means.

## Results

### Baseline Characteristics

A total of 4588 participants were included in the analysis, of whom 413 (9.0%) self-reported physician-diagnosed asthma (current asthma). Compared with participants without asthma, those with asthma were more likely to be female (74.8% vs 60.7%, *p* < 0.001) and differed in racial/ethnic composition (*p* < 0.001); they were also more likely to have ever smoked (41.6% vs 30.3%, *p* < 0.001), to have ever consumed alcohol (73.8% vs 67.2%, *p* = 0.007), and to have a history of cardiovascular disease (19.6% vs 10.0%, *p* < 0.001) or cancer (15.0% vs 9.2%, *p* < 0.001) (Table 1). Median age was similar between the two groups (54 vs 52 years, *p* = 0.099).

**Table 1.** Baseline characteristics of study participants by asthma status, NHANES 2009–2018.

| Characteristics | Overall, N = 4588 | Non-asthma, N = 4175 | Asthma, N = 413 | P value |
|---|---|---|---|---|
| Sex |  |  |  | <0.001 |
| Female | 2840 (62%) | 2533 (61%) | 309 (75%) |  |
| Male | 1748 (38%) | 1644 (39%) | 104 (25%) |  |
| Age | 52 (37, 67) | 52 (37, 67) | 54 (41, 67) | 0.099 |
| Race |  |  |  | <0.001 |
| Mexican American | 739 (16%) | 701 (17%) | 38 (9%) |  |
| Other Hispanic | 511 (11%) | 461 (11%) | 50 (12%) |  |
| Non-Hispanic White | 1505 (33%) | 1354 (32%) | 151 (37%) |  |
| Non-Hispanic Black | 1012 (22%) | 889 (21%) | 123 (30%) |  |
| Other Race | 821 (18%) | 770 (18%) | 51 (12%) |  |
| Ever smoking |  |  |  | <0.001 |
| Yes | 1437 (31%) | 1265 (30%) | 172 (42%) |  |
| No | 3151 (69%) | 2910 (70%) | 241 (58%) |  |
| Ever alcohol intake |  |  |  | 0.007 |
| Yes | 3111 (68%) | 2806 (67%) | 305 (74%) |  |
| No | 1477 (32%) | 1369 (33%) | 108 (26%) |  |
| CVD |  |  |  | <0.001 |
| Yes | 499 (11%) | 418 (10%) | 81 (20%) |  |
| No | 4089 (89%) | 3757 (90%) | 332 (80%) |  |
| Cancer |  |  |  | <0.001 |
| Yes | 447 (10%) | 385 (9%) | 62 (15%) |  |
| No | 4141 (90%) | 3790 (91%) | 351 (85%) |  |
| Fasting glucose (mg/dL) | 111 (95, 114) | 111 (95, 114) | 117 (95, 120) | 0.021 |
| Glycated haemoglobin (%) | 5.88 (5.30, 6.00) | 5.87 (5.30, 6.00) | 6.05 (5.40, 6.20) | <0.001 |
| HDL-C (mg/dL) | 54 (43, 63) | 54 (43, 63) | 54 (43, 63) | 0.071 |
| LDL-C (mg/dL) | 112 (87, 134) | 112 (87, 135) | 109 (84, 130) | 0.050 |
| TC (mg/dL) | 188 (160, 213) | 188 (160, 213) | 193 (159, 210) | 0.240 |
| TG (mg/dL) | 111 (66, 149) | 111 (66, 138) | 115 (89, 153) | 0.021 |
| Monocyte count<br>(×10<sup>3</sup> cells/µL) | 0.53 (0.40, 0.60) | 0.53 (0.40, 0.60) | 0.51 (0.40, 0.70) | <0.001 |
| Lymphocyte count<br>(×10<sup>3</sup> cells/µL) | 2.05 (1.60, 2.40) | 2.03 (1.60, 2.40) | 2.25 (1.80, 2.60) | 0.014 |
| Segmented neutrophil count<br>(×10<sup>3</sup> cells/µL) | 3.94 (2.80, 4.70) | 3.90 (2.80, 4.60) | 4.29 (3.10, 5.30) | <0.001 |
| Eosinophil count<br>(×10<sup>3</sup> cells/µL) | 0.20 (0.10, 0.20) | 0.19 (0.10, 0.20) | 0.25 (0.10, 0.30) | <0.001 |
| Red blood cell count<br>(×106 cells/µL) | 4.67 (4.33, 5.00) | 4.67 (4.33, 5.01) | 4.63 (4.35, 4.93) | 0.111 |
| Red cell distribution width (%) | 13.72 (12.90, 14.10) | 13.69 (12.90, 14.10) | 13.98 (13.10, 14.60) | <0.001 |
| Platelet count<br>(×10<sup>3</sup> cells/µL) | 237.41 (194.00, 273.00) | 236.54 (193.00, 271.00) | 246.23 (201.00, 286.00) | 0.037 |
| BMI (kg/m<sup>2</sup>) | 29.77 (24.50, 33.60) | 29.43 (24.40, 33.30) | 33.20 (26.40, 38.50) | <0.001 |
| SPISE | 5.95 (4.31, 7.21) | 6.03 (4.38, 7.28) | 5.20 (3.65, 6.33) | <0.001 |

Data are median (interquartile range) for continuous variables and n (%) for categorical variables. P values are from Mann–Whitney U tests for continuous variables and chi-squared tests for categorical variables, calculated without survey weighting. BMI, body mass index; CVD, cardiovascular disease; HDL-C, high-density lipoprotein cholesterol; LDL-C, low-density lipoprotein cholesterol; SPISE, Single Point Insulin Sensitivity Estimator; TC, total cholesterol; TG, triglycerides.

For metabolic and anthropometric measures, participants with asthma had a higher body mass index (33.2 vs 29.4 kg/m², *p* < 0.001) and a lower SPISE index (5.20 vs 6.03, *p* < 0.001). Fasting plasma glucose (117 vs 111 mg/dL, *p* = 0.021) and glycated haemoglobin (6.05% vs 5.87%, *p* < 0.001) were modestly higher in the asthma group. The lipid profile showed smaller differences: total cholesterol (*p* = 0.240) and HDL cholesterol (*p* = 0.071) did not differ significantly, LDL cholesterol was of borderline significance (*p* = 0.050), and triglycerides were modestly higher in the asthma group (115 vs 111 mg/dL, *p* = 0.021).

With respect to haematological indices, participants with asthma had higher eosinophil (0.25 vs 0.19 ×10³ cells/µL), lymphocyte (2.25 vs 2.03 ×10³ cells/µL), and segmented neutrophil counts (4.29 vs 3.90 ×10³ cells/µL), greater red cell distribution width (13.98% vs 13.69%), and higher platelet counts (246 vs 237 ×10³ cells/µL), whereas monocyte counts were slightly lower (0.51 vs 0.53 ×10³ cells/µL) (*p* < 0.001 for all comparisons except lymphocyte count, *p* = 0.014, and platelet count, *p* = 0.037).

### Association Between the SPISE Index and Asthma Risk

In the full analytic sample (n = 4588; 413 asthma cases), we examined the association between the SPISE index and asthma with survey-weighted logistic regression. All odds ratios (ORs) refer to a 1-unit higher SPISE (Table 2). In the unadjusted model (Model 1), each 1-unit higher SPISE was associated with 14% lower odds of asthma (OR = 0.86, 95% CI 0.79–0.94, *p* < 0.001). Adjustment for age, sex and race (Model 2) left the estimate essentially unchanged (OR = 0.85, 95% CI 0.79–0.93, *p* < 0.001). In the fully adjusted model (Model 3), which additionally included fasting plasma glucose, glycated haemoglobin, smoking, alcohol intake, monocyte, lymphocyte, segmented neutrophil and eosinophil counts, red cell distribution width, platelet count, and history of cardiovascular disease and cancer, the association was attenuated but remained statistically significant (OR = 0.89, 95% CI 0.81–0.98, *p* = 0.022). Across the three models the OR remained between 0.85 and 0.89, indicating that the inverse association was not explained by the covariates included in Model 3.

**Table 2.** Association between SPISE and asthma in survey-weighted logistic regression models (N = 4588)

| Model | OR (95% CI) | *p* value |
|---|---|---|
| Model 1 | 0.86(0.79,0.94) | <0.001 |
| Model 2 | 0.85(0.79,0.93) | <0.001 |
| Model 3 | 0.89(0.81,0.98) | 0.022 |

ORs refer to a 1-unit higher SPISE. Model 1: unadjusted. Model 2: adjusted for age, sex and race. Model 3: additionally adjusted for fasting glucose, glycated haemoglobin, smoking, alcohol intake, the four leucocyte counts (monocytes, lymphocytes, segmented neutrophils, and eosinophils), red cell distribution width, platelet count, and history of cardiovascular disease and cancer. SPISE, Single Point Insulin Sensitivity Estimator.

To characterise the dose–response relationship, we fitted restricted cubic splines (RCS) in the fully adjusted weighted model. Both the overall association and the deviation from linearity were significant (p for overall association < 0.001; p for nonlinearity < 0.001; Figure 1A). The curve was L-shaped. ORs rose steeply as SPISE decreased, reaching approximately 3.1 at the lowest observed value, and flattened near OR = 0.75 at higher values, with the median (5.576) as the reference. Confidence intervals widened progressively at the upper end of the SPISE range.

**Figure 1.**
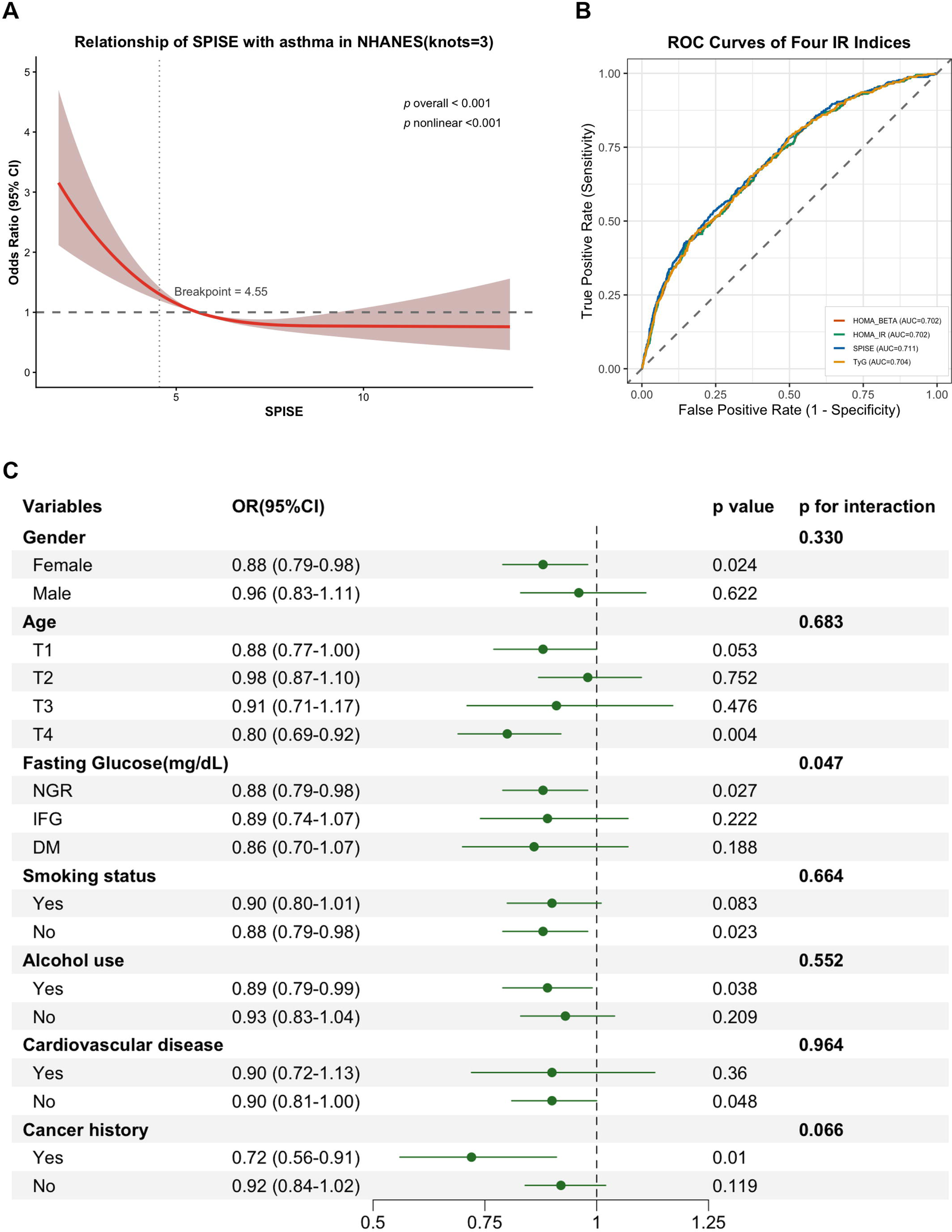
Association of SPISE with asthma and comparison with other insulin-related indices. (A) Restricted cubic spline (three knots) of the odds ratio for asthma by SPISE in the fully adjusted survey-weighted model. The solid line shows odds ratios and the shaded band shows 95% confidence intervals; the dashed horizontal line marks OR = 1, and the vertical dotted line marks the breakpoint at SPISE = 4.55. (B) Receiver operating characteristic curves for SPISE, the TyG index, HOMA-IR, and HOMA-BETA, each fitted with the same adjustment set; area under the curve values are given in the panel legend. (C) Subgroup analyses of the association between SPISE and asthma, adjusted as in Model 3. Points show odds ratios with 95% confidence intervals, and p values are for tests of effect modification within each stratum.

**Figure 2.**
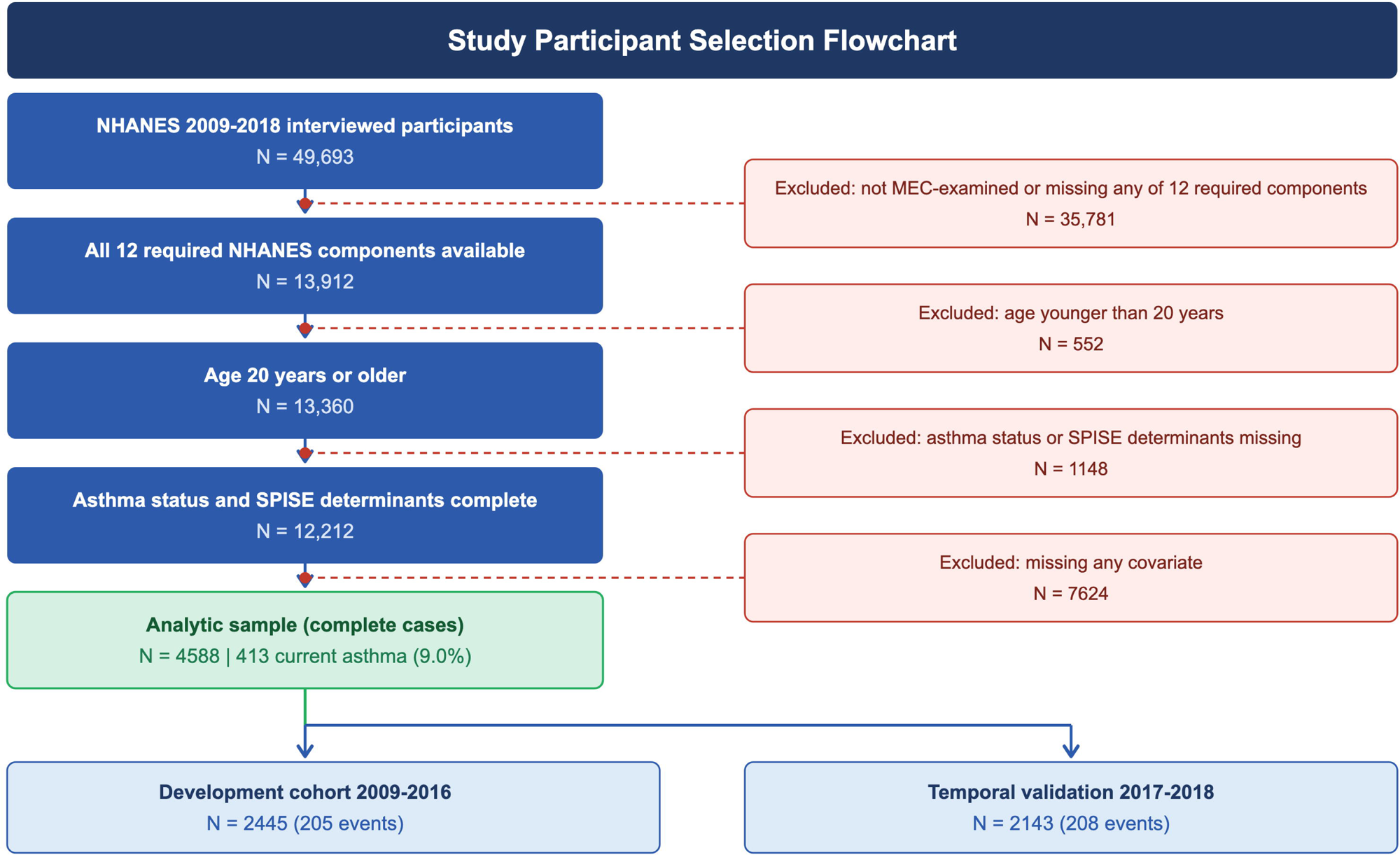
Flow of participants through the study. Numbers of NHANES 2009–2018 participants included and excluded at each step, from the interviewed population through the analytic sample of 4588 adults (413 with current asthma), and the split into the development cohort (2009–2016) and the temporal validation set (2017–2018).

We then fitted a segmented regression model to the fully adjusted logistic model to estimate the breakpoint. The breakpoint was at SPISE = 4.55 (95% CI 3.58–5.51), and a score test supported its existence (*p* = 0.0018). This value coincided with the inflection of the spline curve (vertical line in Figure 1A). Below the breakpoint, within the insulin-resistant range, asthma risk was higher; above it, risk remained low and stable.

### Subgroup Analysis and Effect Modification

Subgroup analyses (Figure 1C) showed that the inverse association between SPISE and asthma was consistent in direction across strata. Interaction tests used the original scale of each variable: age and fasting plasma glucose as continuous variables, and sex, smoking, alcohol intake, and history of cardiovascular disease and cancer as binary variables.

ORs ranged from 0.72 to 0.98 across strata defined by sex (p for interaction = 0.330), age (*p* = 0.683), smoking status (*p* = 0.664), alcohol intake (*p* = 0.552), and history of cardiovascular disease (*p* = 0.964). Estimates in some strata did not reach statistical significance, but all lay below the null value. Fasting plasma glucose showed a nominally significant interaction with SPISE (p for interaction = 0.047), although the stratum-specific ORs (0.86–0.89) indicate little effect modification; this interaction was no longer significant after Bonferroni correction for the seven tests (α = 0.0071). The interaction with cancer history was borderline (*p* = 0.066), with a stronger association among participants with a history of cancer (OR = 0.72, 95% CI 0.56–0.91).

### Discrimination Comparison of Insulin Sensitivity Indices

Because the HOMA indices require measurement of fasting insulin, this analysis was restricted to the 4532 participants with available fasting insulin data (98.8% of the full sample of 4588); the distributions of the four indices in participants with and without asthma are shown in Additional file 1: Table S3. We entered the SPISE index and each of the three insulin-related indices separately into fully adjusted survey-weighted logistic models, with the same adjustment set as Model 3 and a weight of WTMEC2YR/5, and compared their discrimination for asthma (Figure 1B). SPISE yielded the highest AUC (0.711), followed by the TyG index (0.704), HOMA-IR (0.702), and HOMA-BETA (0.702). In bootstrap analysis (500 resamples), the discrimination advantage of SPISE over HOMA-BETA (ΔAUC = 0.009, 95% CI 0.001–0.020, *p* = 0.008) and over HOMA-IR (ΔAUC = 0.009, 95% CI 0.001–0.019, *p* = 0.012) remained statistically significant after Bonferroni correction (α = 0.0167), whereas the difference from TyG did not (ΔAUC = 0.008, 95% CI 0.001–0.018, *p* = 0.024). All absolute differences in AUC were below 0.01.

### Sensitivity analyses

Two sensitivity analyses tested the association under a different exposure coding and under no weighting. When SPISE entered as quartiles with Q1 as reference (cutpoints 4.31, 5.58 and 7.21, defined on the unweighted distribution), the inverse relation was graded (Additional file 1: Table S1). Compared with Q1, the odds of asthma were lower from Q2 through Q4 in the crude and partially adjusted models, and Q4 remained associated with lower odds after full adjustment (OR 0.50, 95% CI 0.29–0.85, *p* = 0.014). Repeating the per-unit analysis without survey weights left the estimates essentially unchanged (Model 1, OR 0.83, 95% CI 0.79–0.87; Model 2, 0.82, 0.77–0.86; Model 3, 0.85, 0.80–0.90; all p < 0.001; Additional file 1: Table S2), which does not suggest a survey-design artefact.

### Feature Selection

All association analyses reported above, other than the index comparison, used the full analytic sample (2009–2018, n = 4588). We then divided the data by survey cycle, before any model development. The four cycles from 2009 to 2016 (n = 2445; 205 asthma cases) formed the training set, which served for feature selection, training, and internal validation. The 2017–2018 cycle (n = 2143; 208 asthma cases) was held out as the temporal external validation set and entered the analysis once, after the model was locked. No training, tuning, or model selection used these data. Variable screening in the training set applied three complementary algorithms, and only features confirmed by all three were retained.

Boruta, which builds on random forest importance, compares each candidate variable with randomly permuted shadow features. Twelve variables exceeded the maximum importance of the shadow features and were retained: SPISE, age, fasting plasma glucose, glycated haemoglobin, monocyte, lymphocyte, neutrophil and eosinophil counts, LDL cholesterol, total cholesterol, history of cancer, and history of cardiovascular disease. Six variables did not exceed that threshold and were rejected: alcohol intake, smoking, sex, red blood cell count, platelet count, and red cell distribution width (Figure 3A). LASSO regression with 10-fold cross-validation retained 11 variables with non-zero coefficients at the penalty that minimised the binomial deviance (lambda.min) (Figure 3B, 3C). RF-RFE evaluated cross-validated error rates for subsets of 4 to 16 features and reached the lowest error rate at 12 features (Figure 3D); cross-validated accuracy over the same subsets followed the same profile (Figure 3E).

**Figure 3.**
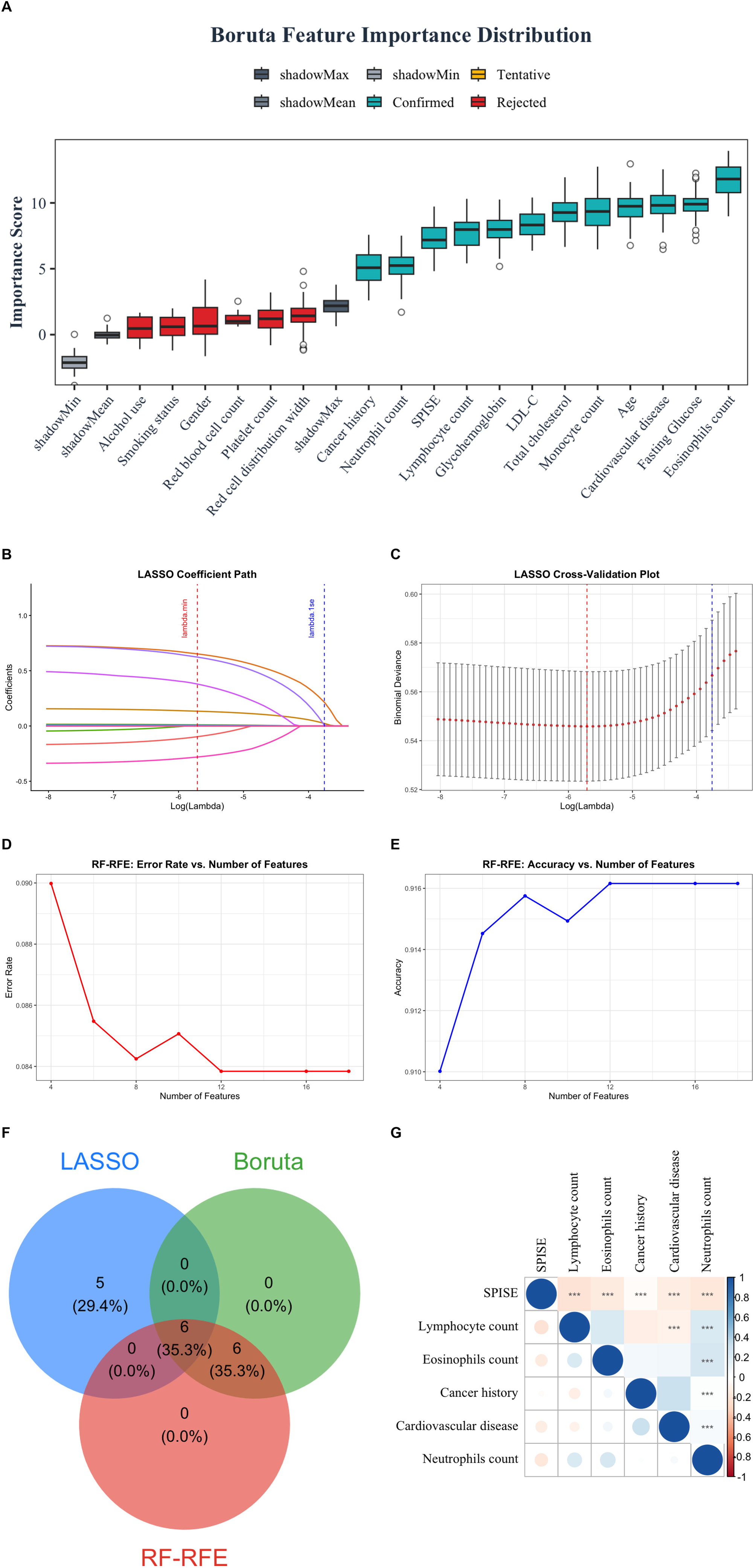
Feature selection. (A) Boruta feature importance distributions. Confirmed, rejected, and tentative variables are shown against the shadow features (shadowMin, shadowMean, shadowMax). (B) LASSO coefficient paths against log(lambda). (C) Ten-fold cross-validated binomial deviance against log(lambda); the dashed lines mark lambda.min and lambda.1se. (D) Cross-validated error rate by number of features for random forest recursive feature elimination. (E) Cross-validated accuracy by number of features for random forest recursive feature elimination. (F) Venn diagram of features retained by Boruta, LASSO, and RF-RFE; six features were retained by all three methods. (G) Spearman correlations among the six selected features.

Six features were selected by all three methods (Figure 3F): SPISE, lymphocyte count, neutrophil count, eosinophil count, history of cancer, and history of cardiovascular disease. These six formed the input set for the machine learning models. Pairwise Spearman correlations among them were weak (Figure 3G).

### Model Development and Internal Validation

In the training set, we compared seven machine learning algorithms: logistic regression, LASSO regression, elastic net, random forest, gradient boosting machine (GBM), k-nearest neighbours, and naive Bayes. All models used the same fold partitions and repeated 5-fold cross-validation (10 repetitions).

Cross-validated AUCs ranged from 0.649 for naive Bayes to 0.673, where elastic net, GBM, and LASSO were effectively tied. Random forest sat just below that group (0.670) and returned the lowest Brier score of any model (0.077), but its calibration slope (0.646) and intercept (−1.03) showed probabilities compressed towards the base rate: below a 10% event rate, a model that keeps its predictions near the base rate earns a low Brier score without being better calibrated, so Brier was used only to separate models of equal discrimination. Within the tied group the three slopes were similar (0.817–0.854) and GBM had the lowest Brier score (0.139, against 0.220 for both LASSO and elastic net). GBM was therefore selected as the final model (Figure 4A–4C).

**Figure 4.**
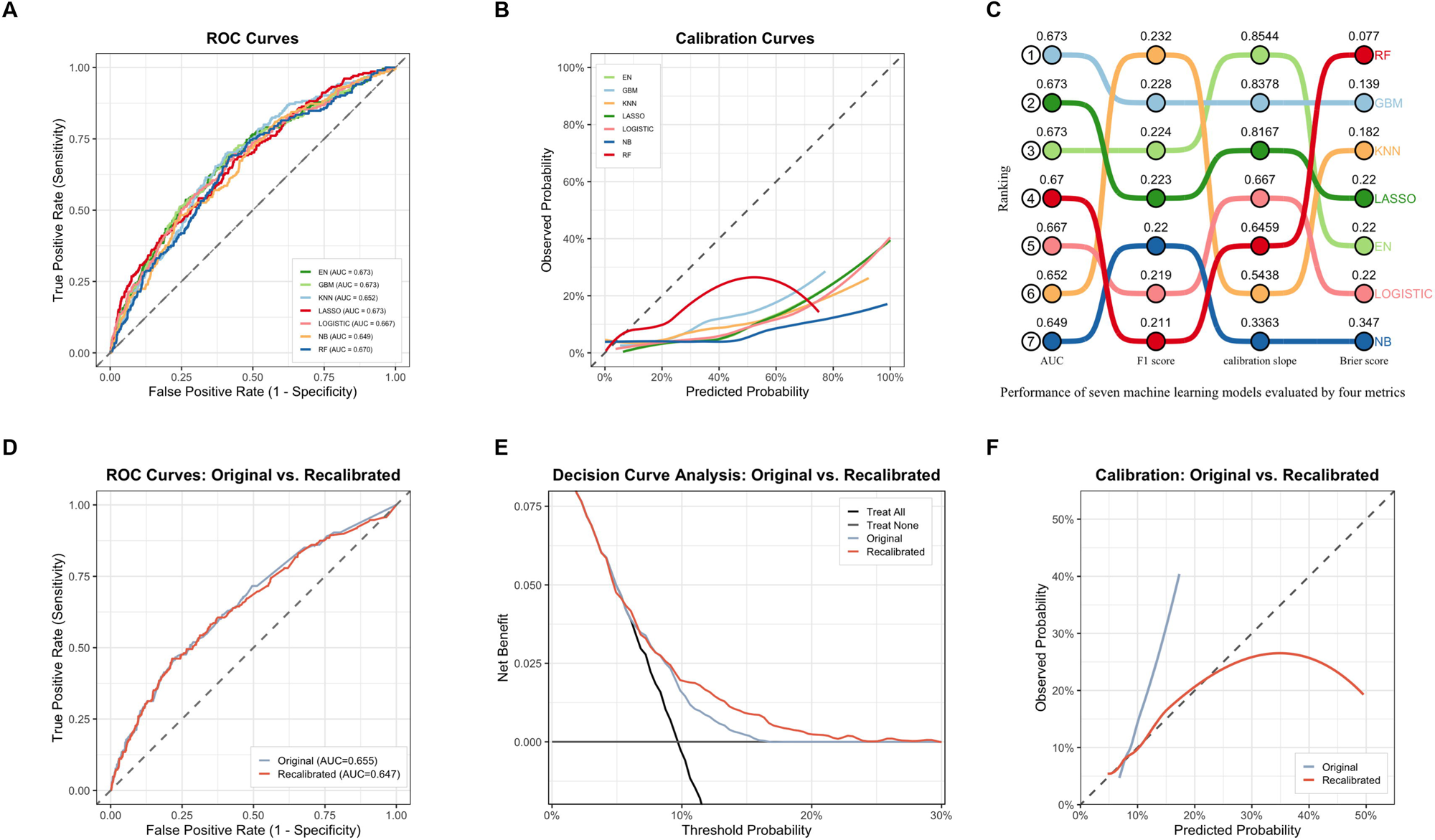
Model comparison and temporal validation. (A) Receiver operating characteristic curves of seven machine-learning models in the development set; area under the curve values are given in the panel legend. (B) Calibration curves of the seven models, observed against predicted probability. (C) Rankings of the seven models by AUC, F1 score, calibration slope, and Brier score. Calibration was assessed by intercept and slope, and Brier scores were computed on probabilities from models trained on SMOTE-balanced folds and are shown for relative comparison only; absolute calibration is reported for the validated model. (D) Receiver operating characteristic curves of the original and recalibrated gradient boosting model in the 2017–2018 validation set. (E) Decision curve analysis of the original and recalibrated model, with treat-all and treat-none references. (F) Calibration of the original and recalibrated model in the validation set, observed against predicted probability.

The final model was internally validated by bootstrap resampling (500 replicates) to estimate and correct for optimism. The apparent AUC was 0.722, the mean optimism 0.031 (2.5th–97.5th percentile interval, −0.004 to 0.066), and the optimism-corrected AUC 0.691, close to the cross-validated estimate of 0.673 (Additional file 1: Figure S1).

### Temporal External Validation and Model Recalibration

The locked final model was applied directly to the 2017–2018 NHANES cycle (n = 2143; 208 asthma cases) without retraining or parameter adjustment. Discrimination was moderate (AUC = 0.655, 95% CI 0.615–0.695). This point estimate was lower than the cross-validated estimate in the development set (0.673), although the 95% CI included that value.

Calibration drifted markedly: the calibration slope was 2.472, and the curve deviated systematically from the ideal diagonal (Figure 4D–4F). The Brier score was 0.0862, close to the null-model value of 0.0876.

We updated the model by logistic recalibration, which re-estimates the intercept and slope while preserving the original risk ranking. Recalibration parameters were estimated by 5-fold cross-fitting within the validation set, so that the updated parameters were not estimated and evaluated in the same observations. Calibration improved markedly: the slope moved to 0.953 and the Brier score fell to 0.0851. Discrimination was essentially unchanged (AUC = 0.647, 95% CI 0.606–0.689); the small change in AUC reflects the fold-specific transformations used in cross-fitting.

In decision curve analysis, the original model had a positive net benefit at threshold probabilities of 10% (0.016) and 15% (0.002), whereas treat-all had a negative net benefit at both thresholds (−0.003 and −0.062). After recalibration, net benefit increased at both prespecified thresholds (0.019 vs 0.016 at 10%; 0.009 vs 0.002 at 15%). The threshold range over which the model exceeded both default strategies widened from 2%–18% for the original model to 2%–30% for the recalibrated model, with the lower bound unchanged.

### SHAP-Based Model Interpretation

To examine which features drive the model’s predictions, we applied SHAP (SHapley Additive exPlanations) to the original locked model (before recalibration) in 200 randomly selected participants from the external validation set. Recalibration applies a linear transformation to the predicted probabilities and leaves the relative contributions of the features unchanged, so the attribution obtained from the original model also describes the recalibrated model.

SPISE accounted for 43.8% of the total attribution and was the strongest predictor (Figure 5A, 5B), followed by eosinophil count (23.9%), history of cardiovascular disease (14.0%), neutrophil count (9.6%), history of cancer (7.4%), and lymphocyte count (1.3%). In the beeswarm plot, high eosinophil counts (red) and a history of cardiovascular disease (red) fell consistently above zero, so both raised the predicted risk. Lymphocyte count, the weakest contributor, showed no clear direction.

**Figure 5.**
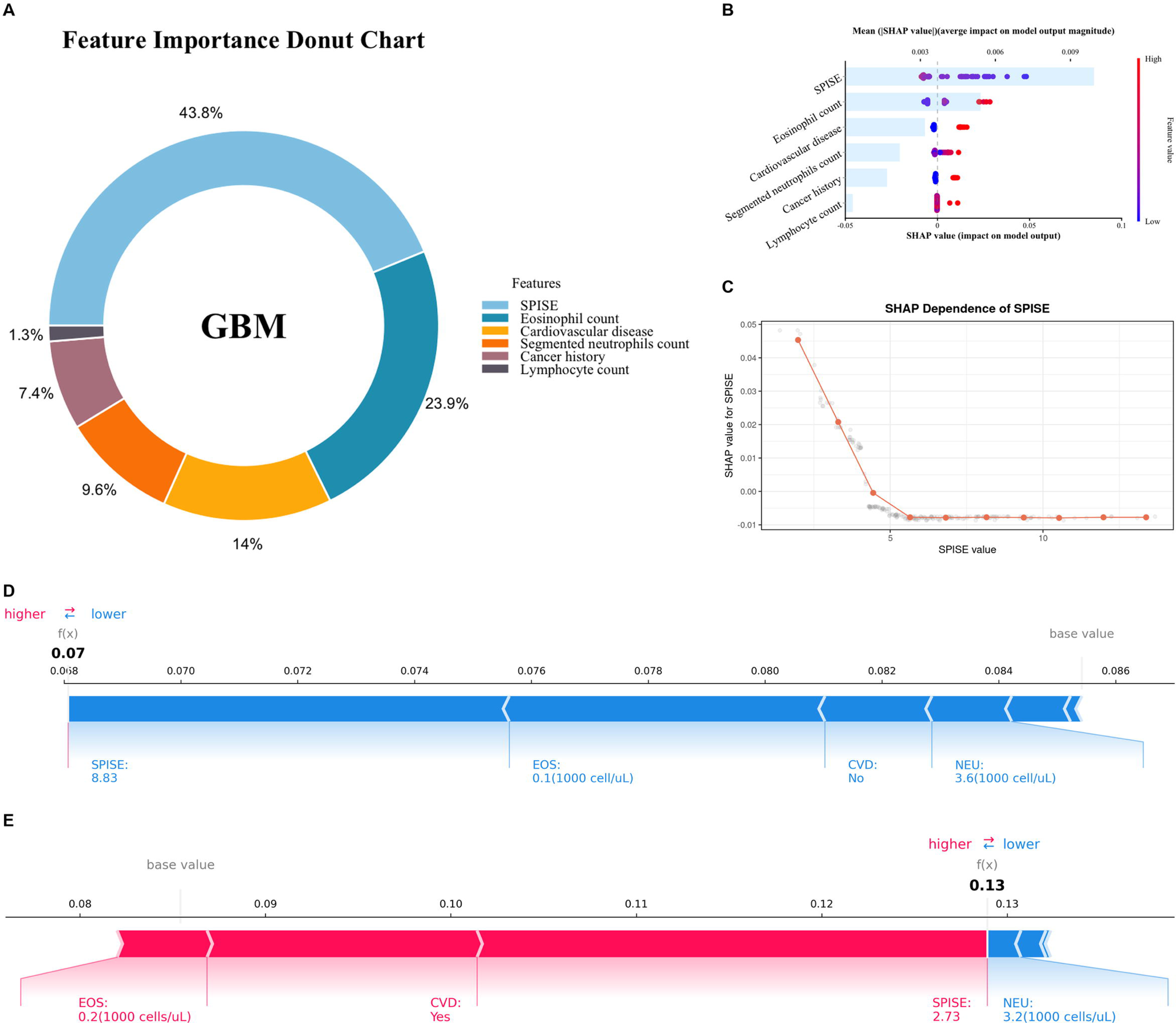
SHAP interpretation of the final gradient boosting model. SHAP values were computed on a sample of 200 participants. (A) Relative contribution of each of the six features to model predictions, shown as a donut chart. (B) SHAP summary plot; each dot represents one participant, coloured by feature value, and the bars show mean absolute SHAP values. (C) SHAP values for SPISE against SPISE; the red line connects decile-binned means. (D, E) Individual explanations for two participants, showing how each feature moves the prediction from the base value of 0.086 to the participant’s predicted risk. (D) A participant with low predicted risk (f(x) = 0.07). (E) A participant with high predicted risk (f(x) = 0.13).

In the dependence plot for SPISE (Figure 5C; decile-binned means), SHAP values were strongly positive at low SPISE, declined rapidly as SPISE rose, crossed zero at an SPISE of about 5, and then plateaued, giving an L-shaped curve. Restricted cubic spline analysis in the development set showed the same shape (deviation from linearity, *p* < 0.001; Figure 1A). The threshold effect thus appears in both the parametric and the machine learning analysis, although the SHAP estimates rest on 200 participants and are correspondingly imprecise.

For two individuals (Figure 5D, 5E; f(x) on the probability scale; base value 0.086 in both), a high SPISE (8.83) moved the lower-risk participant (0.07) below the base value, whereas a history of cardiovascular disease and a low SPISE (2.73, below the breakpoint of 4.55) moved the higher-risk participant (0.13) above it. Both participants lay close to the average predicted risk, so the two plots illustrate the direction of attribution rather than its extremes.

## Discussion

To our knowledge, this is the first study to relate the SPISE index to asthma in adults. In a nationally representative sample of 4588 US adults, SPISE was inversely associated with self-reported asthma in an L-shaped manner, with a risk threshold of 4.55. Of the four indices compared, SPISE ranked first for discrimination; only its advantage over the two HOMA indices remained significant after correction for multiple testing. A gradient boosting machine built on six routine clinical features preserved its risk ranking in temporal external validation (AUC = 0.655) but drifted in calibration; cross-fitted logistic recalibration restored calibration and improved net benefit at clinically relevant thresholds. SHAP attribution identified SPISE as the dominant predictor.

The L-shaped association we observed is compatible with an insulin resistance– systemic inflammation coupling, but with cross-sectional data this interpretation remains a description of a pattern, not causal evidence. Asthma can move the exposure as well as the outcome: oral corticosteroids and the reduction in physical activity that accompanies the disease both lower insulin sensitivity, so a pathway running from asthma to insulin resistance cannot be excluded.

Independent work does place our result in a consistent context. Reviews of the obesity–asthma phenotype describe how obesity raises asthma risk and severity through systemic inflammation and mechanical loading [31]. In the same survey, the TyG index was nonlinearly and positively associated with asthma exacerbation, with a U-shaped relation among men and an inflection at a TyG of 9.15 [8] — the same direction of risk in an index that runs opposite to SPISE. In the most directly relevant study, SPISE was used to quantify insulin resistance in children with obstructive sleep apnoea (Prader–Willi syndrome), in whom it correlated inversely with the obstructive apnoea–hypopnoea index [13]. That study hints that the link between SPISE and respiratory function is not confined to asthma, though a single syndrome-specific sample of 31 children cannot carry that claim on its own.

Within our own data, eosinophil, lymphocyte, and neutrophil counts were all raised in participants with asthma. This fits a chronic airway and systemic inflammatory state, but it does not show that inflammation mediates the association.

The threshold shape also admits a less biological reading. A steep rise in risk below the breakpoint is compatible with an insulin-resistant state acting as a discrete risk condition rather than a continuous dose effect; it is equally compatible with the logarithmic composite structure of SPISE, with measurement error in its components, and with the weight carried by BMI (1.338). SPISE may therefore be partly tracking adiposity, and whether it adds predictive information beyond simple obesity indices is a question our design cannot answer.

The studies reviewed above left two things untested: adult asthma as the outcome, and any comparison of indices inside a common framework. Our analysis addresses both points. In fully adjusted weighted models, SPISE gave the highest AUC (0.711) and remained better than HOMA-BETA and HOMA-IR after correction for multiple testing. To our knowledge, no previous study has compared several insulin-sensitivity indices head to head in adult asthma. We also carried the analysis past association, through consensus feature selection, model development, temporal external validation, and recalibration. To our knowledge, it is also the first asthma prediction model built on an insulin-sensitivity index and validated in a later survey cycle.

The design also differs from that of other machine learning studies in this area. One recent study used the same database and a similar pipeline, selecting features with Boruta and validating with a random split [15]. Its discrimination was lower but in a similar range (AUC = 0.640), and validation was internal. A random split asks whether a model generalises within the population it was built on. Temporal validation asks whether it still ranks risk in a population surveyed years later, where prevalence and case mix have drifted. That is the question deployment poses.

Two of the discrimination figures in this paper do not sit on the same footing. The 0.711 for SPISE came from a weighted model with fifteen covariates, fitted and evaluated in the same 4532 participants; the 0.655 came from a six-feature model applied unchanged to a later cycle. Read side by side, they invite the conclusion that the model is worse than the index it was built on, which is not what they show. In a post hoc comparison, a model containing SPISE alone reached an AUC of 0.605 (95% CI 0.562–0.647) in the 2143 participants of the validation cycle, and the six features ranked risk about 0.05 better in those same participants (paired bootstrap 95% CI 0.01–0.09). Much of the distance between 0.711 and 0.605 is carried by the adjustment set: age, sex, race, smoking and the metabolic covariates discriminate in their own right. What the six features add to the index is modest, and it rests largely on the eosinophil count, the second contributor in the attribution and the one with a direct airway rationale.

Beyond the substantive question, the workflow itself may be of use to others building prediction models from metabolic markers. Temporal validation, rather than the modelling, did most of the work. Prevalence rose from 8.4% across the training cycles to 9.7% in 2017–2018 and calibration drifted markedly. The ranking of risk survived, so discrimination transferred while the scale did not. That is the pattern expected of prediction models as populations change [28], and it matches recent reports of calibration deteriorating over time while discrimination holds [32]. For models developed from population surveys, a random split therefore says little about deployment value. The next cycle of the same survey is the cheapest external test available.

Recalibration was estimated by 5-fold cross-fitting rather than on the whole validation set. Estimating updating parameters and then evaluating the updated model in the same observations inflates performance [29]. The post-update calibration reported here therefore carries none of that optimism. The same procedure applies to any model that has to be maintained across periods or settings.

Parsimony paid off in a modest way. Consensus of the three algorithms reduced 18 candidate variables to six routine features. Cross-validated discrimination was close to that of the LASSO and elastic net models, and in temporal validation the six-feature GBM held its ranking. This is what the sample-size literature predicts when events are few: fewer predictors, less overfitting [33]. Parsimony also helps in a second way, by making the model easier to inspect. SHAP showed SPISE dominating and an L-shaped threshold, the same shape the spline analysis produced, so its logic can be read off rather than assumed.

For now the model’s clinical value is proof of concept at the research level, not a screening tool ready for deployment, and any move into practice carries preconditions. With moderate discrimination and a validation prevalence of 9.7%, a threshold set near prevalence makes a poor rule-in test. At a 10% threshold, sensitivity is about 0.55 and the positive predictive value about 15%. Of every 100 people flagged as high risk, roughly 15 would actually have asthma. That is not a basis for population screening or for confirmation before diagnostic workup. We state the figure here rather than leave it to be inferred.

Within that boundary, the defensible use is risk enrichment at the research level. Preselecting high-risk subgroups for epidemiological follow-up or for an intervention trial concentrates later testing where the yield is higher. Asthma goes undiagnosed in 20% to 70% of cases in community settings [34], and enrichment of this kind is the standard legitimate use of a moderately discriminating prognostic model under the FDA prognostic enrichment framework [35]. In decision curve analysis, net benefit is a relative measure defined within the framework itself. A gain over treat-all therefore does not, by itself, constitute evidence of clinical utility. What separates the two is the positive predictive value.

Translation would depend on four preconditions: an outcome confirmed by spirometry, prospective validation, the addition of inflammatory markers such as fractional exhaled nitric oxide or specific IgE, and recalibration in the target population before deployment. Two claims should not be conflated here. SPISE has aetiological and monitoring value as a metabolic marker, and that value rests on evidence from other diseases. The maturity of the prediction model built on it is a separate question, and the former does not depend on the latter.

What supports the result is mostly design. The data derive from a probability sample of US adults, so the association describes a population rather than a clinic series. The four indices were put on one endpoint with one adjustment set, without which the differences between them would not be interpretable. The model was locked before the 2017–2018 cycle was opened, and that cycle was entered once, so the external estimate carries no selection from repeated looks. Recalibration parameters were cross-fitted, so the post-update calibration was estimated and reported on different observations.

These findings are bounded in several ways. The design is cross-sectional, so the direction of the association cannot be settled and reverse causation stays open. Asthma was self-reported, and about one third of physician-diagnosed cases cannot be confirmed by standardised testing [36]. Misclassification of that kind distorts both the association and apparent model performance. The data come from one national survey, so transportability is untested, and the calibration drift we observed means that deployment elsewhere requires recalibration in the target population and routine maintenance [17]. SPISE overlaps with BMI, and its incremental value over simple adiposity indices is untested. Nor were FeNO or specific IgE available; the model sees only routine examination variables. The fasting glucose and SPISE interaction (*p* = 0.047) does not survive correction for multiple comparisons and is exploratory.

## Conclusions

Lower SPISE, an insulin-resistance surrogate built against the hyperinsulinaemic–euglycaemic clamp, was independently associated with higher odds of asthma in 4588 US adults from a nationally representative survey. The threshold sat near 4.55 (95% CI 3.58–5.51). SPISE discriminated asthma better than HOMA-IR and HOMA-BETA, although the difference from TyG did not remain significant after correction for multiple testing. A six-feature gradient boosting model kept its discrimination in a later survey cycle (AUC 0.655), and recalibration brought predicted and observed risks into agreement.

To our knowledge, no earlier study has related SPISE to asthma, and none has taken an insulin-resistance-based asthma model into a later period. Neither point supports clinical use: with this calibration behaviour and a self-reported outcome, the model is a tool for research enrichment, not screening. What remains is whether it travels to other populations, whether insulin resistance and airway inflammation are coupled as the threshold implies, and whether enrichment improves yield when tested prospectively.

## Data Availability

The NHANES data used in this study are publicly available from the Centers for Disease Control and Prevention (https://wwwn.cdc.gov/nchs/nhanes/). The complete analysis pipeline is available at https://github.com/cao050713/nhanes-spise-asthma and is archived on Zenodo (version 1.1.0; https://doi.org/10.5281/zenodo.24341564).

https://wwwn.cdc.gov/nchs/nhanes/

https://github.com/cao050713/nhanes-spise-asthma

https://doi.org/10.5281/zenodo.24341564

## List of abbreviations

AIC: Akaike information criterion
AUC: area under the receiver operating characteristic curve
BMI: body mass index
CI: confidence interval
CVD: cardiovascular disease
FDA: US Food and Drug Administration
FeNO: fractional exhaled nitric oxide
FEV1: forced expiratory volume in one second
GBM: gradient boosting machine
HDL-C: high-density lipoprotein cholesterol
HOMA-BETA: homeostatic model assessment of β-cell function
HOMA-IR: homeostatic model assessment of insulin resistance
IgE: immunoglobulin E
LASSO: least absolute shrinkage and selection operator
LDL-C: low-density lipoprotein cholesterol
NCHS: National Center for Health Statistics
NHANES: National Health and Nutrition Examination Survey
OR: odds ratio
PSU: primary sampling unit
RCS: restricted cubic splines
RF-RFE: random forest recursive feature elimination
RFE: recursive feature elimination
SHAP: SHapley Additive exPlanations
SMOTE: Synthetic Minority Over-sampling Technique
SPISE: Single Point Insulin Sensitivity Estimator
TC: total cholesterol
TG: triglycerides
Th1: T helper 1 cells
Th17: T helper 17 cells
TRIPOD+AI: Transparent Reporting of a multivariable prediction model for Individual Prognosis Or Diagnosis – Artificial Intelligence
TyG: triglyceride–glucose index

## Declarations

### Ethics approval and consent to participate

This study used publicly available, de-identified data from the National Health and Nutrition Examination Survey (NHANES). The survey protocols were approved by the National Center for Health Statistics (NCHS) Ethics Review Board, and all participants provided written informed consent. The present secondary analysis was approved by the institutional ethics committee (approval number 2025062-56).

### Consent for publication

Not applicable. This manuscript does not contain any individual person’s data in any form.

### Registration and protocol

This study is a secondary analysis of publicly available survey data. It was not registered, and no analysis protocol was prepared in advance.

### Patient and public involvement

No patients or members of the public were involved in the design, conduct, interpretation or reporting of this study.

### Authors’ contributions

Xuanang Cao performed the data processing and the statistical analysis, and drafted part of the manuscript. Haokuan Yu contributed to the writing of the manuscript and verified the data, the analyses and the final text. Ran Ma assisted in checking and verifying the manuscript. Yingqian Zhang supervised the study design and revised the manuscript. All authors read and approved the final manuscript and agree to be accountable for all aspects of the work.

## Acknowledgements

The authors thank the National Center for Health Statistics for conducting the National Health and Nutrition Examination Survey and for making the data publicly available without restriction.

## Declaration of generative AI and AI-assisted technologies in the writing process

During the preparation of this work the authors used Kimi K2.8 to improve the readability and language of the manuscript. After using this tool, the author reviewed and edited the content as needed and takes full responsibility for the content of the published article.

## Additional files

Additional file 1 (DOCX). Sensitivity analyses of the SPISE–asthma association and internal validation of the prediction model. The file contains Table S1 (association between SPISE quartiles and asthma in survey-weighted logistic regression models, N = 4588), Table S2 (association between SPISE and asthma in unweighted logistic regression models, N = 4588), Table S3 (distributions of the four insulin-resistance indices by asthma status in the insulin subsample, N = 4532), and Figure S1 (internal validation of the gradient boosting machine model by bootstrap resampling).

## References

1. Global Initiative for Asthma. Global Strategy for Asthma Management and Prevention. 2026. https://ginasthma.org/reports/. Accessed 16 Nov 2026.

2. GBD 2019 Chronic Respiratory Diseases Collaborators. Global burden of chronic respiratory diseases and risk factors, 1990–2019: an update from the Global Burden of Disease Study 2019. eClinicalMedicine. 2023;59:101936. 10.1016/j.eclinm.2023.101936.

3. Beuther DA, Sutherland ER. Overweight, obesity, and incident asthma: a meta-analysis of prospective epidemiologic studies. Am J Respir Crit Care Med. 2007;175:661–6. 10.1164/rccm.200611-1717OC.

4. Parasuaraman G, Ayyasamy L, Aune D, Sen A, Nagarajan R, Rajkumar P, et al. The association between body mass index, abdominal fatness, and weight change and the risk of adult asthma: a systematic review and meta-analysis of cohort studies. Sci Rep. 2023;13:7745. 10.1038/s41598-023-31373-6.

5. Peters U, Dixon AE, Forno E. Obesity and asthma. J Allergy Clin Immunol. 2018; 141: 1169–79. 10.1016/j.jaci.2018.02.004.

6. Peters MC, Schiebler ML, Cardet JC, Johansson MW, Sorkness R, DeBoer MD, et al. The Impact of Insulin Resistance on Loss of Lung Function and Response to Treatment in Asthma. Am J Respir Crit Care Med. 2022;206:1096–106. 10.1164/rccm.202112-2745OC.

7. Baffi CW, Wood L, Winnica D, Strollo PJ, Gladwin MT, Que LG, et al. Metabolic Syndrome and the Lung. Chest. 2016;149:1525–34. 10.1016/j.chest.2015.12.034.

8. Jin Z, Sun W, Huang J, Zhou M, Zhang C, Zhao B, et al. Association between triglyceride glucose index and asthma exacerbation: A population-based study. Heart Lung. 2025;70:1–7. 10.1016/j.hrtlng.2024.11.005.

9. Cheng C, Zhang L. Association Between Triglyceride-Glucose Index and Development of Asthma in US Adolescents: A Cross-Sectional Study. Allergy Asthma Immunol Res. 2024;16:640–51. 10.4168/aair.2024.16.6.640.

10. Jiang P, Lu H, Jiang Y, Li F, Wen Y, Wang C, et al. Association between the triglyceride-glucose index and mortality in the asthma population. Respir Med. 2025;239:107989. 10.1016/j.rmed.2025.107989.

11. Qu H, Xie Q, Yang Y, Shao Y, Li C. Exploring the association between triglyceride glucose index-related obesity indices and asthma-COPD overlap: NHANES 2001 to 2018. Medicine (Baltimore). 2025;104:e44294. 10.1097/MD.0000000000044294.

12. Paulmichl K, Hatunic M, Højlund K, Jotic A, Krebs M, Mitrakou A, et al. Modification and Validation of the Triglyceride-to-HDL Cholesterol Ratio as a Surrogate of Insulin Sensitivity in White Juveniles and Adults without Diabetes Mellitus: The Single Point Insulin Sensitivity Estimator (SPISE). Clin Chem. 2016;62:1211–9. 10.1373/clinchem.2016.257436.

13. Güney AZ, Akpınar OT, Gökden M, Yılmaz F, Korkmaz Ç, Öztosun BN, et al. Obstructive sleep apnoea severity and insulin resistance in children with Prader-Willi Syndrome: the SPISE index as a candidate metabolic marker. Eur J Pediatr. 2026;185:826. 10.1007/s00431-026-07506-0.

14. Rajkomar A, Dean J, Kohane I. Machine Learning in Medicine. N Engl J Med. 2019;380:1347–58. 10.1056/NEJMra1814259.

15. Zou L, Zhao J, Ruan Y, Wang Y. Machine learning and nomogram prediction model to explore the relationship between monocyte-to-high-density lipoprotein cholesterol ratio and asthma: results from the NHANES 2001–2018. Eur J Med Res. 2025;30:868. 10.1186/s40001-025-03147-5.

16. Van Calster B, McLernon DJ, van Smeden M, Wynants L, Steyerberg EW, Topic Group ‘Evaluating diagnostic tests and prediction models’ of the STRATOS initiative. Calibration: the Achilles heel of predictive analytics. BMC Med. 2019;17:230. 10.1186/s12916-019-1466-7.

17. Moons KGM, Kengne AP, Grobbee DE, Royston P, Vergouwe Y, Altman DG, et al. Risk prediction models: II. External validation, model updating, and impact assessment. Heart. 2012;98:691–8. 10.1136/heartjnl-2011-301247.

18. Collins GS, Moons KGM, Dhiman P, Riley RD, Beam AL, Van Calster B, et al. TRIPOD+AI statement: updated guidance for reporting clinical prediction models that use regression or machine learning methods. BMJ. 2024;385:e078378. 10.1136/bmj-2023-078378.

19. Durrleman S, Simon R. Flexible regression models with cubic splines. Stat Med. 1989;8:551–61. 10.1002/sim.4780080504.

20. Muggeo VMR. Estimating regression models with unknown break-points. Stat Med. 2003;22:3055–71. 10.1002/sim.1545.

21. Muggeo VMR. segmented: an R package to fit regression models with broken-line relationships. R News. 2008;8:20–5.

22. Steyerberg EW. Clinical prediction models: a practical approach to development, validation, and updating. 2nd ed. Cham: Springer; 2019. 10.1007/978-3-030-16399-0.

23. Kursa MB, Rudnicki WR. Feature Selection with the Boruta Package. J Stat Softw. 2010;36:1–13. 10.18637/jss.v036.i11.

24. Tibshirani R. Regression Shrinkage and Selection Via the Lasso. J R Stat Soc Ser B Stat Methodol. 1996;58:267–88. 10.1111/j.2517-6161.1996.tb02080.x.

25. Guyon I, Weston J, Barnhill S, Vapnik V. Gene Selection for Cancer Classification using Support Vector Machines. Mach Learn. 2002;46:389–422. 10.1023/A:1012487302797.

26. Friedman JH. Greedy function approximation: a gradient boosting machine. Ann Stat. 2001;29:1189–232. 10.1214/aos/1013203451.

27. Vickers AJ, Elkin EB. Decision curve analysis: a novel method for evaluating prediction models. Med Decis Making. 2006;26:565–74. 10.1177/0272989X06295361.

28. Van Houwelingen JC, Le Cessie S. Predictive value of statistical models. Stat Med. 1990;9:1303–25. 10.1002/sim.4780091109.

29. Janssen KJM, Moons KGM, Kalkman CJ, Grobbee DE, Vergouwe Y. Updating methods improved the performance of a clinical prediction model in new patients. J Clin Epidemiol. 2008;61:76–86. 10.1016/j.jclinepi.2007.04.018.

30. Lundberg SM, Lee S-I. A unified approach to interpreting model predictions. In: Advances in Neural Information Processing Systems 30 (NIPS 2017). Red Hook, NY: Curran Associates, Inc.; 2017. p. 4765–74.

31. Sin DD, Sutherland ER. Obesity and the lung: 4. Obesity and asthma. Thorax. 2008;63:1018–23. 10.1136/thx.2007.086819.

32. Davis SE, Greevy RA, Lasko TA, Walsh CG, Matheny ME. Detection of calibration drift in clinical prediction models to inform model updating. J Biomed Inform. 2020;112:103611. 10.1016/j.jbi.2020.103611.

33. Riley RD, Snell KI, Ensor J, Burke DL, Harrell Jr FE, Moons KG, et al. Minimum sample size for developing a multivariable prediction model: PART II - binary and time-to-event outcomes. Stat Med. 2019;38:1276–96. 10.1002/sim.7992.

34. Aaron SD, Boulet LP, Reddel HK, Gershon AS. Underdiagnosis and Overdiagnosis of Asthma. Am J Respir Crit Care Med. 2018;198:1012–20. 10.1164/rccm.201804-0682CI.

35. Viele K, Girard TD. Risk, Results, and Costs: Optimizing Clinical Trial Efficiency through Prognostic Enrichment. Am J Respir Crit Care Med. 2021;203:671–2. 10.1164/rccm.202009-3649ED.

36. Aaron SD, Vandemheen KL, FitzGerald JM, Ainslie M, Gupta S, Lemière C, et al. Reevaluation of Diagnosis in Adults With Physician-Diagnosed Asthma. JAMA. 2017;317:269–79. 10.1001/jama.2016.19627.

