## Supplemental Tables S1-S3 and Figure S1 for "Association of the SPISE insulin-resistance index with asthma and development of a machine learning prediction model with temporal external validation in US adults: a cross-sectional analysis and prediction model study, NHANES 2009–2018"

**Additional file 1: Table S1 Association between SPISE quartiles and asthma in survey-weighted logistic regression models (N = 4588)**

| Model | Q2 | Q3 | Q4 | P for trend |
| --- | --- | --- | --- | --- |
| Model 1 | 0.66 (0.46,0.94) | 0.53 (0.35,0.79) | 0.41 (0.26,0.65) | <0.001 |
| Model 2 | 0.67 (0.47,0.96) | 0.52 (0.34,0.80) | 0.38 (0.24,0.61) | <0.001 |
| Model 3 | 0.75 (0.52,1.08) | 0.66 (0.44,1.01) | 0.50 (0.29,0.85) | 0.008 |

Q1 (reference) comprised 1147 participants with 168 asthma cases (14.6%); Q2, Q3 and Q4 each comprised 1147 participants with 100 (8.7%), 76 (6.6%) and 69 (6.0%) asthma cases, respectively. Quartile cut-points were 4.31, 5.58 and 7.21. ORs compare each quartile with Q1. Model 1: unadjusted. Model 2: adjusted for age, sex, and race. Model 3: additionally adjusted for fasting glucose, glycated haemoglobin, smoking, alcohol intake, the four leucocyte counts (monocytes, lymphocytes, segmented neutrophils, and eosinophils), red cell distribution width, platelet count, and history of cardiovascular disease and cancer. All models used survey-weighted logistic regression with weights of WTMEC2YR/5. P for trend was estimated with the quartile rank entered as an ordinal variable.

**Additional file 1: Table S2 Association between SPISE and asthma in unweighted logistic regression models (N = 4588)**

| Model | OR (95% CI) | p value |
| --- | --- | --- |
| Model 1 | 0.83(0.79,0.87) | <0.001 |
| Model 2 | 0.82(0.77,0.86) | <0.001 |
| Model 3 | 0.85(0.80,0.90) | <0.001 |

ORs refer to a 1-unit higher SPISE. The three models are identical to those in Table 2 but were fitted by ordinary (unweighted) logistic regression on the same complete cases, to test whether the survey design drove the estimates. Estimates were materially unchanged relative to the survey-weighted analysis in Table 2.

**Additional file 1: Table S3 Distributions of the four insulin-resistance indices by asthma status in the insulin subsample (N = 4532)**

| Index | Overall (N = 4532) | Non-asthma (n = 4126) | Asthma (n = 406) | P value |
| --- | --- | --- | --- | --- |
| SPISE | 5.58 (4.30,7.21) | 5.64 (4.38,7.28) | 4.80 (3.64,6.33) | <0.001 |
| TyG | 8.54 (8.10,8.98) | 8.53 (8.09,8.97) | 8.62 (8.18,9.03) | 0.007 |
| HOMA-IR | 2.71 (1.61,4.80) | 2.66 (1.59,4.67) | 3.28 (2.04,6.17) | <0.001 |
| HOMA-beta | 91.33 (57.47,145.78) | 89.61 (56.84,143.35) | 105.53 (66.92,174.16) | <0.001 |

Data are median (interquartile range). P values are from Mann–Whitney U tests, calculated without survey weighting (consistent with Table 1). The subsample comprises the 4532 participants of the full sample (N = 4588) with fasting insulin measurements. SPISE, Single Point Insulin Sensitivity Estimator; TyG, triglyceride–glucose index = ln[fasting triglycerides (mg/dL) × fasting glucose (mg/dL)/2]; HOMA-IR = fasting insulin (µU/mL) × fasting glucose (mg/dL)/405; HOMA-beta = 360 × fasting insulin (µU/mL)/(fasting glucose (mg/dL) − 63); HOMA, homeostatic model assessment. Higher SPISE indicates greater insulin sensitivity, whereas higher TyG, HOMA-IR and HOMA-beta indicate greater insulin resistance.

**Additional file 1: Figure S1 Internal validation of the gradient boosting machine model by bootstrap resampling**

A: Distribution of the optimism statistic (AUC difference) across 500 bootstrap replicates; the solid red line marks the mean optimism (0.031) and the dashed red lines the 2.5th and 97.5th percentiles (−0.004 and 0.066). B: AUC of the gradient boosting machine model at the three validation stages: cross-validation on the development sample (0.673), apparent performance of the full model (0.722), and the bootstrap-corrected estimate after subtracting the optimism (0.691); the red arrow marks the optimism correction of −0.031.

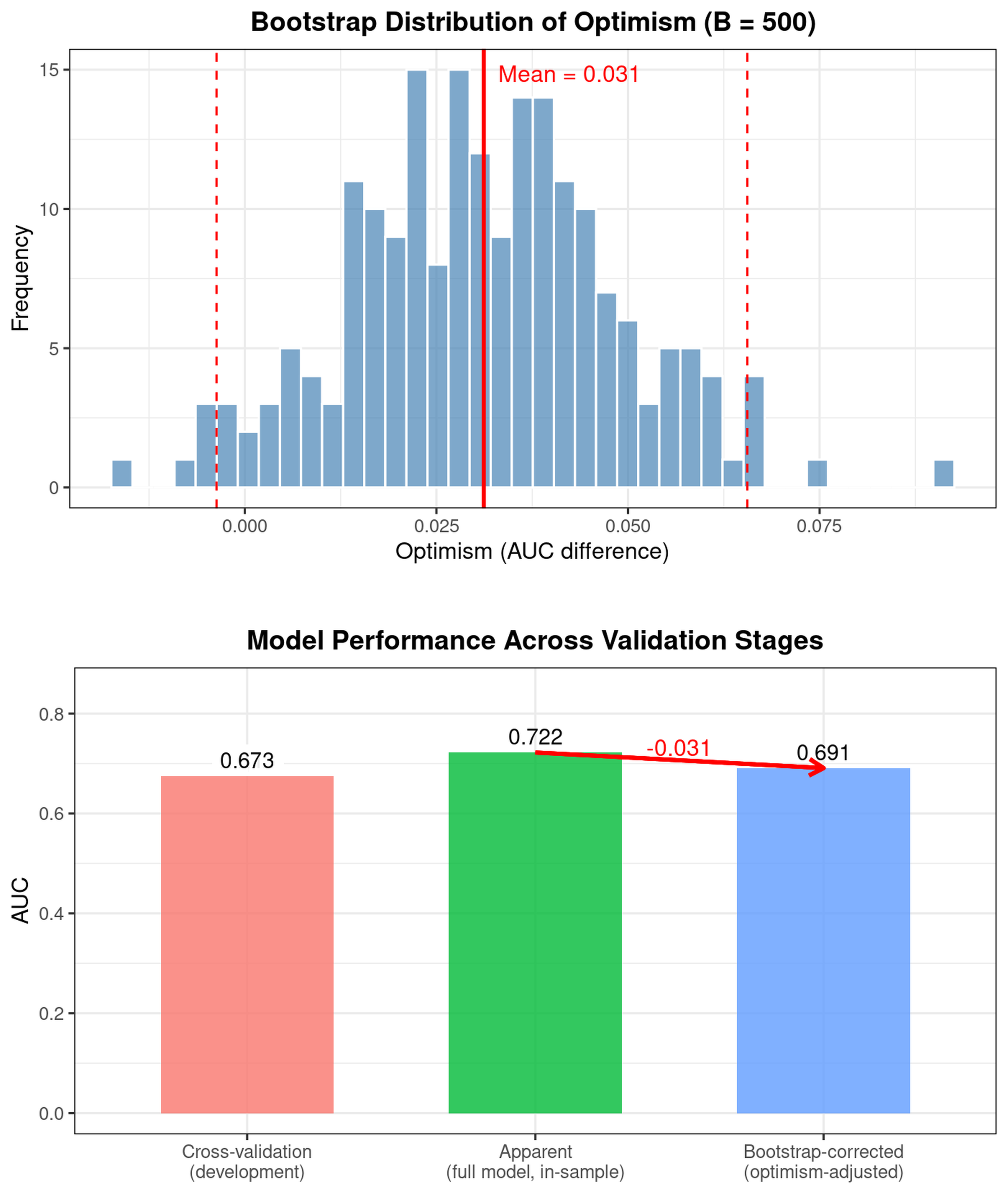
